# Can we rely on perceived exertion to assess resistance training intensity in geriatric rehabilitation? Test-retest reliability and construct validity of patient-rated perceived exertion

**DOI:** 10.64898/2026.12.17.26370748

**Authors:** R.H. Rebel, E.B. Smit, K.H.L. Gerrits, M. Pijnappels, W.G. Groen

## Abstract

**Background:** In geriatric rehabilitation (GR), resistance training intensity is often not systematically assessed, and direct one-repetition maximum (1RM) testing is not recommended because of safety and feasibility concerns. We evaluated test–retest reliability and construct validity of patient-rated perceived exertion (RPE), and reliability of the ten-repetition maximum (10RM) test, repetitions in reserve (RIR), and physiotherapist-rated RPE.

**Methods:** We included 69 patients (mean age 77±8 years; 61% female) and 18 physiotherapists across eight GR facilities. Patients performed a leg press protocol aimed at determining their 10RM during two sessions 3-7 days apart. Patients and physiotherapists rated exertion using the Borg 6-20 scale and patients reported RIR. We assessed test-retest reliability using intraclass correlation coefficients (ICC) and construct validity of patient-rated RPE by testing five predefined hypotheses.

**Results:** Patient-rated RPE showed poor test–retest reliability (ICC=0.23, 95% CI −0.02–0.45) and did not meet the predefined criterion for sufficient construct validity, as only three of five predefined hypotheses were confirmed. The 10RM test showed excellent reliability (ICC=0.93, 95% CI 0.86–0.96), although a systematic increase in estimated strength was observed at retest. RIR showed moderate reliability (ICC=0.62, 95% CI 0.44–0.75), whereas physiotherapist-rated RPE showed poor test–retest reliability (ICC=0.45, 95% CI 0.23–0.62).

**Conclusion:** In GR, patient-rated RPE showed poor test-retest reliability and inconclusive construct validitity. These findings do not support the use of patient-rated or physiotherapist-rated RPE as standalone measures of resistance training intensity. The 10RM test is the most reliable method, with RIR as a possible adjunct.

**KEY SUMMARY POINTS:** *Aim:* To evaluate the test-retest reliability and construct validity of patient-rated rating of perceived exertion (RPE) for assessing resistance training intensity in geriatric rehabilitation, and to evaluate the test-retest reliability of the 10 repetition maximum (10RM) test, repetitions in reserve (RIR) and physiotherapist-rated RPE

*Findings:* In 69 inpatients across eight GR facilities, patient-rated RPE (ICC 0.23) showed poor test-retest reliability. Only three of five predefined hypotheses for construct validity were confirmed, indicating insufficient evidence of construct validity. The 10RM test showed excellent test-retest reliability (ICC 0.93), RIR showed moderate reliability (ICC 0.62), and physiotherapist-rated RPE showed poor reliability (ICC 0.45).

*Message:* In geriatric rehabilitation, patient-rated and physiotherapist-rated RPE should not be used as standalone measures of resistance training intensity. Performance-based assessment using the 10RM test provides a more reliable approach, with RIR as a potential adjunct.

## INTRODUCTION

Geriatric rehabilitation (GR) is an intervention aimed at improving physical functioning, activity and participation in older or frail adults with disabling impairments [1]. Patients are typically admitted to GR after an acute decline in their ability to perform activities of daily living, maintain balance or walk independently. This decline may result from events such as stroke, falls causing (hip) fractures or medical treatments (e.g. surgery or chemotherapy for cancer) and often occurs alongside preexisting multimorbidity. In GR, improving physical fitness and muscle strength are important aspects to establish improvements in physical functioning and quality of life, as well as reducing the risk of falls [2–4]. Progressive resistance training is an established method for increasing muscle strength in older adults, but achieving meaningful strength gains requires an adequate training stimulus [3, 5–8].

In GR, particularly among patients with orthopaedic impairments assessment of training intensity is usually not part of standard care [9–11]. In general, direct 1RM testing is considered the gold standard for assessing maximal dynamic muscle strength as indicator for resistance training intensity. In healthy older adults, training at 70-79% of the one-repetition maximum (1RM, i.e. the maximum weight a person can lift while maintaining proper technique) has shown an effective intensity for achieving strength gains [5]. In several clinical populations, including older adults with frailty, diabetes, mild cognitive impairment or arthritis, exercising at moderate-to-high intensities (60-80% of 1RM) is also recommended [12]. However its application in GR is limited because of concerns regarding feasibility and safety in frail older adults [9, 13]. It is relevant to note that without safe, reliable and feasible measures to assess intensity, physiotherapists have limited ability to validly prescribe, monitor and progressively adjust training loads. This may result in an insufficient training stimulus, potentially limiting strength gains and functional recovery [5].

To overcome these disadvantages an alternative to direct 1RM testing could be used. International guidelines on exercise in older adults and clinical populations recommend different methods, such as the submaximal ten-repetition maximum (10RM) test and Rating of Perceived Exertion (RPE), supported by clinical judgement (e.g., visible signs of effort or fatigue), to guide resistance training intensity [4, 12]. However, recommendations across guidelines differ substantially, reflecting uncertainty about which of these methods are most appropriate for assessing resistance training intensity in frail older adults.

Of these methods, RPE is often used in clinical practice. RPE scales, including the Borg RPE 6-20, are patient-reported measures of exercise intensity that capture the patient’s subjective experience of effort and demonstrate good reliability in various populations, including healthy older adults [14–16]. Across studies, RPE generally correlates with relative training intensity (i.e. % of 1RM), but the strength of this association varies across populations and assessment protocols [17]. Perceived exertion may be influenced by factors such as health status, sedentary lifestyle and cognitive impairment [15, 18–21]. Although RPE-based exercise prescription can be effective for improving muscle strength over time, RPE may not accurately reflect the relative mechanical load during individual training sessions [22–24]. Moreover, evidence on the measurement properties of RPE (i.e. test-retest reliability) comes primarily from studies in younger adults and healthy or community-dwelling older adults, with limited evidence in frail patients undergoing GR [15], and construct validity is lacking.

In addition to RPE, alternative methods are available. The 10RM test determines the maximum load that can be lifted for ten repetitions with appropriate technique and has demonstrated good-to-excellent test-retest reliability of the 10RM test in older adults and clinical populations [25–27]. However, evidence regarding its feasibility in patients undergoing GR remains limited [9]. Repetitions in reserve (RIR), defined as the number of repetitions a patient believes they could still perform before reaching task failure, is an additional patient-reported measure for assessing training intensity [28, 29]. Although RIR has shown promise for monitoring resistance training intensity in younger, trained populations, its reliability in frail older adults remains unknown [30]. Finally, physiotherapists may base their estimates on observations, such as breathing patterns, movement quality and visible signs of fatigue. Although clinical judgement is important when tailoring resistance training exercises, little is known about the reliability of physiotherapist-rated exertion in GR [12].

For accurate, reliable and safe prescription of resistance training intensity in GR, insight is needed into the measurement properties of the various resistance training intensity assessments. Because patient-rated RPE is commonly used in clinical practice, the primary aim of this study was to evaluate construct validity and test-retest reliability of patient-rated RPE for assessing resistance-training intensity in patients undergoing geriatric rehabilitation. As a secondary aim, we evaluated the test–retest reliability of three other methods: the 10RM test, RIR and physiotherapist-rated RPE.

## METHODS

### Study design

We conducted a multicentre observational clinimetric study with a repeated-measures design to evaluate test retest reliability and construct validity, following and reporting according to the COnsensus-based Standards for the selection of health Measurement INstruments (COSMIN) guidelines for studies on measurement properties [31]. Data collection took place from January 2026 to June 2026 in eight inpatient GR facilities in the Netherlands, recruited through the University Network of Organisations for care for older adults (UNO Amsterdam). The Medical Ethics Review Committee of Amsterdam UMC determined that this study was not subject to the Dutch Medical Research Involving Human Subjects Act (WMO) and therefore did not require formal ethical approval (reference number: 2025.1016). All patients and physiotherapists provided written informed consent prior to the start of study procedures. All procedures were performed in accordance with the 1964 Helsinki Declaration and its later amendments.

### Participants

Patients admitted to GR were eligible if resistance training was part of their rehabilitation program and were able to safely perform the leg press exercise according to the therapist based on clinical judgement. Patients were excluded if severe cognitive impairment prevented them from understanding or completing the study procedures. Participating physiotherapists were employed at the study sites and had at least two years of professional experience in GR. Interested patients and participating physiotherapists received written and verbal information about the study. We aimed to include at least 50 participants, corresponding to a sample size rated as good according to the COSMIN methodological quality criteria for studies on measurement properties [32].

### Measures

#### Ten Repetition Maximum test

Patients performed a leg press 10RM test under guidance of their therapist, aimed at identifying the maximum load that could be lifted approximately ten times with proper technique (range 8 to 14 repetitions, although sets of up to 15 repetitions were permitted to reflect clinical practice). Because the number of repetitions performed could vary between attempts, the 1RM was estimated from the load and number of repetitions performed using the Brzycki formula [33]. The highest estimated 1RM of a session was used as the performance-based outcome for all analyses. This outcome is hereafter referred to as the estimated 1RM. The 10RM testing protocol also provided the exercise sets during which patient-rated RPE, RIR and physiotherapist-rated RPE were assessed.

#### Patient-rated Perceived Exertion

Patient-rated perceived exertion was assessed by the researcher using the colour-coded Dutch version of the Borg RPE 6-20 scale. The scale ranges from 6 (no exertion at all) to 20 (maximal exertion), with higher scores indicating greater perceived effort. Patients were instructed to rate the exertion experienced in their leg muscles during the preceding leg press set, rather than general fatigue or discomfort. To standardise interpretation of the scale, patients received instructions and underwent a memory-based anchoring procedure before testing. For the low anchor, patients identified the sensation in their leg muscles at rest; for the high anchor, they recalled a previous experience of maximal exertion in their leg muscles [15, 34]. Patient-rated RPE was recorded immediately after each exercise set.

#### Repetitions in reserve

Repetitions in reserve (RIR) was assessed as the number of additional repetitions patients perceived they could have performed before reaching task failure [29]. Immediately after each leg press set, patients were asked by the researcher: “How many repetitions do you think you could still have performed if you really had to continue?”. Responses were recorded as whole numbers ranging from 0 to 10, with lower scores indicating greater perceived proximity to task failure.

#### Physiotherapist-rated Rating of Perceived Exertion

Physiotherapist-rated RPE was assessed using the same Borg RPE 6-20 scale. Physiotherapists’ estimated the exertion experienced by the patient during each leg press set, based on observable indicators of effort, including breathing frequency, limb shaking, facial expression, changes in repetition duration and compensatory movements [34]. Ratings were recorded immediately after each set, independently of and blinded to the patient’s own RPE rating.

### Procedure

Participating physiotherapists received standardised instructions on all study procedures prior to data collection. An overview of leg press equipment characteristics per facility is provided in Online Resource 1 (Online Resource 1, Table 1).

**Table 1.** Demographic and clinical characteristics of patients in geriatric rehabilitation.

| **Characteristic** | **N = 69** |
|---|---|
| Female sex, n (%) | 42 (61) |
| Age, years, mean (SD) | 77 (8) |
| Reason for admission, n (%) |  |
| Orthopedic trauma | 22 (32) |
| Stroke | 18 (26) |
| Amputation | 4 (6) |
| Other | 25 (36) |
| Number of comorbidities, median (IQR) | 4 (2–6) |
| Functional independence (Barthel Index), mean (SD) | 11 (4) |
| Total physiotherapy sessions, median (IQR) | 13 (6–17) |

SD, standard deviation; IQR, interquartile range.

Measurements were performed on two occasions, three to seven days apart. Clinical stability of patients between measurements was assumed if no major changes in physical status or training program occurred, as verified by the treating physiotherapist. Where possible, testing conditions were kept consistent between occasions, including leg press equipment, exercise modality (unilateral or bilateral), exercise technique and supervising physiotherapist. Physiotherapists were instructed to practice the leg press technique with the patient in the days before the measurement. The exercise was performed unilaterally or bilaterally based on clinical judgement.

During each measurement session, patients had three attempts to reach the highest possible load. The physiotherapist selected the initial load and increased it if the patient completed more than 15 repetitions with correct technique. After each set, the load and number of repetitions were recorded. The physiotherapist independently rated RPE, blinded to the patients’ own rating. The patient then reported their RPE and RIR to the researcher, blinded to the physiotherapist. Rest intervals between sets lasted two minutes. The load and any changes in load were not communicated to the patient. No verbal encouragement was provided during exercise to limit motivational variability between physiotherapists. At the second measurement, the load from the first measurement was used as the reference for the first attempt. Demographic and clinical data were extracted from medical records.

### Statistical analysis

All statistical analyses were done using IBM SPSS Statistics v 31 (IBM Corp, Armonk, NY). We summarised patient characteristics and outcome measures using descriptive statistics.

#### Test-retest reliability

We evaluated reliability using intraclass correlation coefficients (ICC, two-way random-effects model with absolute agreement), for the patient-rated RPE, the estimated 1RM, RIR and physiotherapist-rated RPE. For RPE measures and RIR, the scores corresponding to the set yielding the highest estimated 1RM at each measurement occasion were selected for analysis. We reported ICC values with 95% confidence intervals and interpreted them according to established thresholds (<0.50 poor, 0.50–0.75 moderate, 0.75–0.90 good, >0.90 excellent)[35]. Systematic change between measurements was assessed using paired samples t-tests. We quantified measurement error using the standard error of measurement (SEM) [31]. Agreement between measurements was examined using Bland–Altman plots, including the mean difference and 95% limits of agreement [36].

#### Construct validity

We assessed construct validity of patient-rated RPE using five a priori hypotheses (Table 3), formulated based on expected relationships with other measures and expected group differences. At the load corresponding to 75-85% of the estimated 1RM, patients were expected to report moderate-to-high exertion (Borg 14-18) [17, 37]. We expected patient-rated and physiotherapist-rated RPE to correspond, as both reflect the demands of the same exercise set [34]. Perceived exertion was expected to increase as load increased across successive sets during the 10RM test [17, 24]. Higher RPE was expected to correspond to fewer repetitions in reserve as both constructs are anchored to the same subjective experience of effort relative to maximal capacity [28–30]. We did not anticipate sex-related differences in RPE as perceived effort reflects individual exercise capacity rather than absolute load, consistent with the majority of prior literature [15]. Hypothesis 3 was analysed using a linear mixed model with load per set as a fixed effect and a random intercept per patient, estimated using maximum likelihood.

Construct validity was considered sufficient if at least 75% of the predefined hypotheses were confirmed. Correlation coefficients are interpreted as weak (r<0.39), moderate (r=0.40–0.69) or strong (r>0.70) [38].

#### Sensitivity analyses

First, we assessed differences in patient-rated RPE between patients performing the leg press unilaterally and bilaterally (Mann-Whitney U test). Test–retest reliability was estimated separately for patients performing unilateral and bilateral leg press exercises, and the resulting ICC estimates and 95% confidence intervals were compared descriptively. Second, we repeated the test-retest reliability analyses of the estimated 1RM and patient-rated RPE in a subgroup of patients whose maximal set comprised 8-14 repetitions at both measurement occasions, to assess the robustness of the findings to variation in the number of repetitions performed.

Statistical significance was set at α=0.05. Results are reported with 95% confidence intervals to indicate the precision of the estimates. We examined patterns of missing data prior to analysis. Participants who completed only one measurement were included in descriptive and construct validity analyses. Test–retest reliability analyses were restricted to participants with valid measurements at both time points for the respective outcome. Missing values in correlation analyses were handled using pairwise deletion [31].

## RESULTS

### Participants

A total of 69 patients were included from eight GR facilities, of whom 65 completed both measurements and were included in the test-retest analysis. Reasons for not completing both measurements were early discharge (n=3) and hospital readmission (n=1). Demographic and clinical characteristics of the included patients are presented in Table 1. Eighteen physiotherapists participated, with a median experience in GR of 17 years (IQR 9 to 26).

### Test-retest reliability

No statistically significant systematic change was found between measurement 1 and measurement 2 for patient-rated RPE (p=0.59) or physiotherapist-rated RPE (p=0.89). Significant systematic differences were found for the estimated 1RM (mean difference 5.61 kg, 95% CI 2.76 to 8.46, p<0.001, Cohen’s d 0.49) and RIR (mean difference -0.72, 95% CI -1.42 to -0.02, p=0.046, Cohen’s d 0.25).

Test-retest reliability of the patient-rated RPE (ICC=0.23) was poor. Test-retest reliability was excellent for the estimated 1RM (ICC=0.93), moderate for RIR (ICC=0.62) and poor for physiotherapist-rated RPE (ICC=0.45). All reliability results, including 95% confidence intervals and measurement error, are presented in Table 2 and Bland-Altman plots are presented in Figure 1.

**Figure 1.**
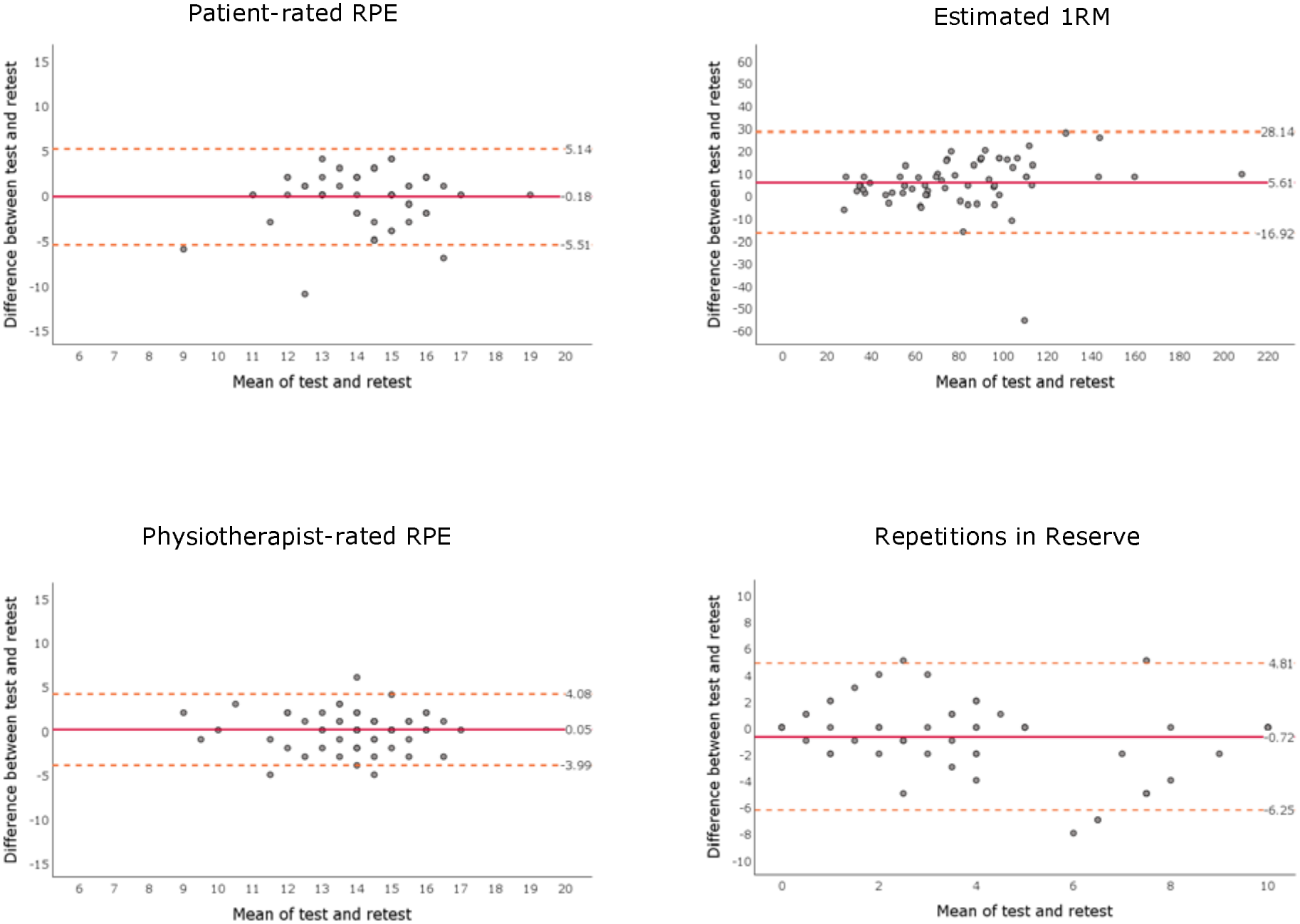
Bland-Altman plots of the four different assessment methods. The solid horizontal line represents the mean bias (systematic difference between measurements). The dashed horizontal lines represent the upper and lower 95% limits of agreement, calculated as the bias ± 1.96 times the standard deviation of the differences. The x-axis represents the mean of the two measurements and the y-axis represents the difference between the two measurements. 1RM = one-repetition maximum; RPE = rating of perceived exertion; SD = standard deviation.

**Table 2.** Test–retest reliability of estimated one-repetition maximum derived from the 10RM test, patient-rated rating of perceived exertion, repetitions in reserve and physiotherapist-rated rating of perceived exertion.

| **Measure** | **N** | **M1<br>Mean (SD)** | **M2<br>Mean (SD)** | **ICC (95% CI)** | **SEM** | **Interpretation** |
|---|---|---|---|---|---|---|
| Patient-rated RPE | 65 | 14.40 (2.08) | 14.22 (2.28) | 0.23 (−0.02–0.45) | 1.90 | Poor |
| Estimated 1RM | 65 | 77.73 (32.80) | 83.34 (35.10) | 0.93 (0.86–0.96) | 9.01 | Excellent |
| Physiotherapist-rated RPE | 65 | 13.93 (1.98) | 13.98 (1.92) | 0.45 (0.23–0.62) | 1.44 | Poor |
| RIR | 64 | 4.55 (3.57) | 3.83 (2.92) | 0.62 (0.44–0.75) | 2.03 | Moderate |

ICC = intraclass correlation coefficient; SEM = standard error of measurement; RM = repetition maximum; RIR = repetitions in reserve; RPE = rating of perceived exertion; M1 = measurement 1; M2 = measurement 2; SD = standard deviation; CI = confidence interval.
ICC interpreted as: poor <0.50; moderate 0.50–0.75; good 0.75–0.90; excellent >0.90.
RIR was missing for one patient at measurement 2 (N = 64).

### Construct validity

Of the five predefined hypotheses for patient-rated RPE, only three were confirmed. The COSMIN threshold of 75% for sufficient construct validity was not met.

For *hypothesis* 1, 54% of patients (n=37) fell within the expected range of 14-18 during their highest estimated 1RM set, differing significantly from the predefined threshold. For *hypothesis* 2, a significant moderate positive correlation was found between patient-rated and physiotherapist-rated RPE (Spearman’s rho=0.45, p<0.001). Hypothesis 2 was therefore confirmed. For *hypothesis* 3, the linear mixed model showed a significant positive association between load and RPE (β=0.05, 95% CI 0.04 to 0.07, p<0.001). This corresponds to an increase of approximately 0.5 scale points per 10 kg increase in load, confirming the hypothesis. For *hypothesis* 4, a significant correlation was found between RIR and patient-rated RPE (Spearman rho=–0.29, p=0.017). The direction of the correlation was as expected, but the magnitude did not meet the predefined threshold of Spearman’s rho <-0.40. For *hypothesis* 5, no statistically significant difference in mean patient-rated RPE was found between males and females (t(67)=–0.32, p=0.745). Hypothesis 5 was therefore not rejected.

### Sensitivity analyses

Of the 69 included patients, 18 performed the leg press unilaterally due to a fracture or prosthesis (n=14) or lower- or upper-limb amputation (n=4). Of the 65 patients in the test-retest sample, 17 performed the leg press unilaterally. No significant difference in patient-rated RPE was found between unilateral and bilateral patients at measurement 1 (Mann-Whitney U=323.0, Z=–1.907, p=0.057) and at measurement 2 (Mann-Whitney U=347.0, Z=– 0.935, p=0.350). Reliability analyses showed comparable reliability patterns across subgroups (Online Resource 1, Table 2), supporting the decision to include both groups in the primary analyses.

In a subgroup of patients who performed 8-14 repetitions in their maximal set (n=25), 72% reported an RPE within the expected range, meeting the predefined threshold (one-sample binomial test, p=0.512).

## DISCUSSION

The primary aim of this study was to evaluate the test-retest reliability and construct validity of patient-rated RPE for assessing resistance training intensity in GR. Patient-rated RPE showed poor test-retest reliability and did not meet the prespecified criterion for sufficient construct validity, providing limited support for its use as a standalone intensity measure. In addition, the estimated 1RM from the 10RM test showed excellent test-retest reliability, RIR moderate test-retest reliability and physiotherapist-rated RPE poor test-retest reliability

### Patient-rated Rate of Perceived Exertion

Patient-rated RPE showed poor test-retest reliability and insufficient construct validity. Poor reliability was due to within-person variability across repeated measurements (Online Resource 1, Table 3), suggesting that changes in RPE scores may reflect measurement error rather than true differences in perceived exertion [39, 40]. With a SEM of about two scale points, individual RPE scores may vary considerably because of measurement error, potentially affecting decisions about training intensity. Although RPE is generally reliable in healthy adults, several GR-specific factors, such as fluctuating health status, limited exercise experience, cognitive impairment, pain and motivation, may increase inconsistency [15, 18–21, 41]. Cognitive impairment and higher exercise intensity have been suggested to reduce RPE reliability in older adults [18, 21].

**Table 3.** Predefined hypotheses and results for construct validity of patient-rated RPE.

| **No.** | **Hypothesis** | **Result** | **Confirmed** |
|---|---|---|---|
| 1. | At least 70% of patients will report moderate-to-high perceived exertion (Borg RPE 14–18) during the leg press exercise set at which the highest estimated 1RM was achieved. | 54% (n = 37); p = 0.003 | No |
| 2. | Patient-rated RPE will correlate at least moder-ately with physiotherapist-rated RPE (Spearman rho > 0.40) when both are assessed during the same leg press exercise set. | rho = 0.45, p < 0.001 | Yes |
| 3. | Within a single measurement session, patient-rated RPE will increase as the load increases across successive exercise sets, reflecting a signif-icant positive relationship between load and pa-tient-rated RPE. | β = 0.05, p < 0.001 | Yes |
| 4. | Patients reporting fewer RIR will report higher perceived exertion, reflected in a negative corre-lation between RIR and patient-rated RPE (Spearman rho < −0.40). | rho = −0.29, p = 0.017 | No |
| 5. | Mean patient-rated RPE will not differ significant-ly between male and female patients during the leg press exercise (p > 0.05). | t(67) = −0.32, p = 0.745 | Yes |

RPE = rating of perceived exertion; 1RM = one-repetition maximum; SD = standard deviation; rho = Spearman correlation coefficient. Construct validity considered sufficient if ≥75% of predefined hypotheses confirmed. Correlation coefficients interpreted as weak (r < 0.39), moderate (r = 0.40–0.69), or strong (r > 0.70).

Our findings provided inconclusive evidence for the construct validity of patient-rated RPE, as the threshold for sufficient construct validity was not met. Two considerations may help interpret these findings. First, some hypotheses relied on the assumption that the testing protocol elicited the intended exercise intensity. However, most patients (64%) exceeded the predefined range of 8 to 14 repetitions during their highest load set, suggesting that the intended intensity may not have been consistently achieved. This may have influenced the expected relationships between RPE and exercise intensity. In line with this, the proportion of patients reporting the expected RPE range increased from 54% to 72% among those completing 8–14 repetitions, suggesting that test execution may influence validity estimates, although subgroup findings should be interpreted cautiously. Second, the 10RM test and patient-rated RPE capture different aspects of resistance training intensity. While the estimated 1RM provides a performance-based estimate of maximal muscular strength, patient-rated RPE reflects the subjective perception of muscular effort, which may also be influenced by factors other than external load [42]. Neurological disorders, fear of movement and motivation could also alter the expressions of effort independently of the external training load. In addition, the interpretation of the Borg scale itself may have influenced our findings. The Dutch Borg scale uses the term ‘heavy’, which may lead patients to rate perceived weight rather than perceived exertion [30]. Whether patients in this population fully understood the scale and the anchoring instructions is unclear, which may explain some of the variability in RPE ratings.

RPE is recommended in Dutch and international guidelines for determining the intensity of resistance training, but there is no GR-specific evidence [4, 12]. Bishop et al. recommended RPE as an adjunct method for prescribing exercise intensity when maximal or laboratory-based assessments are not appropriate, and called for further research [43]. Our results support this more cautious position against the current guidelines. Taken together, the poor test-retest reliability and inconclusive evidence for construct validity do not support patient-rated RPE as a standalone measure of resistance training intensity in GR.

### Ten Repetition Maximum Test

The estimated 1RM derived from the 10RM test showed excellent test-retest reliability, consistent with previous literature reporting high reliability of the 10RM test in both healthy adults and in a clinical population, with ICC values of 0.90-0.99 for the leg press [25, 26, 44]. We observed a modest increase in the estimated 1RM from the 10RM test at retest, likely reflecting familiarisation with the testing procedure, although changes in strength or test performance cannot be ruled out [8, 25, 44, 45]. The SEM of 9.01 kg indicates that individual estimated 1RM values may vary substantially because of measurement error, supporting the use of a familiarisation session before clinical prescription.

Several aspects of the protocol warrant considerations. Most patients performed 15 repetitions during their highest-load set, indicating that the intended repetition maximum may have not been reached. This may have affected the accuracy of the estimated 1RM, particularly because prediction equations become less precise when applied to higher repetition numbers [46, 47]. Furthermore, non-standardised load increments and limited familiarization with the testing procedure, may have contributed to variation between sessions. Nevertheless, the estimated 1RM demonstrated the highest test-retest reliability of all measures evaluated. Given that resistance training intensity is often not systematically assessed in GR, a structured repetition maximum testing protocol may provide a useful basis for prescribing and progressively adjusting training loads [9, 10].

### Repetitions in reserve

RIR, reflecting perceived proximity to task failure, showed moderate test-retest reliability, in contrast to the poor reliability patient-rated RPE. RIR decreased at retest, alongside an increase in estimated 1RM. Although RIR and RPE have been proposed to be complementary and inversely related, we observed only a weak negative correlation between them, suggesting that they may capture different aspects of perceived effort [28, 30]. A concrete repetition count may be easier for patients to interpret and report consistently than abstract rating of exertion [30]. Given its moderate reliability, RIR may be a useful adjunct to performance-based measures in this population, although it remains unclear whether RIR and RPE are best used separately or in combination [30, 43].

### Physiotherapist-rated Rate of Perceived Exertion

Physiotherapist-rated RPE showed poor test-retest reliability, indicating that clinician-rated estimates of patient exertion vary over time. Physiotherapists infer internal effort from observable signs such as breathing pattern, facial expression, movement velocity, repetition duration and compensatory movements. These signs can be physiological expressions of exertion, but translating them into a standardised RPE rating seems challenging. [48, 49]. The observable expression of exertion for the same patient may vary between sessions and may be interpreted differently by physiotherapists. In GR, this may be further complicated by pain [50]. Moreover, applying the Borg 6-20 scale as a clinician-rated outcome extends its use beyond its original purpose.

Few studies have assessed the measurement properties of observer- or clinician-rated RPE. Steele et al. reported acceptable trainer-rated RPE in older adults, but in a very small sample [34]. Emmanuel et al. found that trained coaches misjudged proximity to task failure, underscoring the limitations of external observation even among experienced trainers [49]. Given the limited evidence, the poor reliability we found in this study is a reason for caution when physiotherapists estimate exertion in GR. Nevertheless, clinical observation remains valuable for monitoring movement quality and ensuring patient safety. Our findings suggest that it should complement, rather than replace, structured assessment of resistance training intensity.

### Strengths and limitations

A major strength of this study is that it was conducted across eight geriatric rehabilitation facilities with a diverse patient population. This setting reflects clinical practice and enhances external validity and generalizability of the findings.

This study has several limitations. First, only the leg press exercise as a testing modality was evaluated in patients that were able to perform this type of exercise, limiting generalisability to patients that perform other resistance exercises, such as functional weight-bearing movements. Second, physiotherapists’ experience with 10RM testing or the Borg RPE 6-20 scale varied, and they received only written and verbal instructions. Because of the demands of clinical practice, standardised familiarisation and prior practice of the procedure were not always feasible. Third, equipment and load increments varied across facilities and the actual load displaced for a given weight could differ across sites. Fourth, the 1RM was estimated from the 10RM test rather than directly measured and the accuracy of the Brzycki formula could not be verified in this study. Fifth, some hypotheses were derived from literature from healthier populations and which may not fully apply to the relatively frail GR population. As no previous studies in GR were available, these hypotheses represented the best available basis. Finally, patient-rated RPE was assessed at the set yielding the highest estimated 1RM during each measurement session. Because the loads and repetitions could differ between sessions, the observed variability in RPE may partly reflect differences in exercise intensity rather than measurement error alone. Although these factors may have influenced the measurement properties observed, this approach also reflects routine GR practice, in which testing is performed using the equipment and resources available at each facility.

#### Implications for practice and future research

Our findings indicate that clinicians should be careful when using patient-rated or physiotherapist-rated RPE as a standalone intensity measure in this population. The estimated 1RM derived from a structured repetition maximum testing protocol may provide a more reliable basis for assessing and adjusting resistance training loads. RIR showed moderate reliability and may serve as an adjunct to the performance based assessment. Future studies should evaluate other measurement properties, including construct validity and criterion validity. In addition, future research should focus on improving the standardisation and clinical applicability of resistance training intensity assessment in GR. This includes refining the 10RM testing protocol by standardising physiotherapist training, narrowing the repetition range, using familiarisation sessions, and standardising load increments. Future work should also examine whether resistance training experience or familiarisation improves the reliability of patient-rated RPE and RIR. Finally, the clinical value of structured intensity assessment should be examined to determine whether it leads to greater improvements in muscle strength and physical functioning compared with current practice.

## Conclusion

In geriatric rehabilitation, patient-rated RPE showed poor test-retest reliability, while evidence for its construct validity remained inconclusive. These findings do not support its use as a standalone measure of resistance training intensity. Among the other methods evaluated, the 10RM test showed excellent test-retest reliability, whereas RIR showed moderate reliability and physiotherapist-rated RPE showed poor reliability. Performance-based assessment may provide a more reliable basis for assessing resistance training intensity in this population, with RIR as a potential adjunct.

## Supporting information

Online Resource 1

## DISCLOSURES AND DECLARATIONS

### Compliance with ethical standards

The Medical Ethics Review Committee of Amsterdam UMC determined that this study was not subject to the Dutch Medical Research Involving Human Subjects Act (WMO) and therefore did not require formal ethical approval (reference number: 2025.1016)All patients and physiotherapists provided written informed consent prior to the start of study procedures. All procedures were performed in accordance with the 1964 Helsinki Declaration and its later amendments.

### Data availability

The data that support the findings of this study are available on reasonable request from the corresponding author. The data are not publicly available due to them containing information that could compromise research participant privacy/consent.

## Acknowledgements

We would like to thank all participating patients and physiotherapists and student assistants Kim Besse and Charlotte Dijkstra for their valuable contribution to the data collection. We used Grammarly Pro to improve the language of the manuscript.

## Author Contributions

All authors contributed to the study conception and design. Data collection and analysis were performed by RR. The first draft of the manuscript was written by RR and all authors commented on previous versions of the manuscript. All authors read and approved the final manuscript.

## REFERENCES

1. Grund S, Gordon AL, van Balen R, Bachmann S, Cherubini A, Landi F, et al. European consensus on core principles and future priorities for geriatric rehabilitation: consensus statement. Eur Geriatr Med. 2020;11(2):233–238. 10.1007/s41999-019-00274-1

2. Shen Y, Shi Q, Nong K, Li S, Yue J, Huang J, et al. Exercise for sarcopenia in older people: A systematic review and network meta-analysis. J Cachexia Sarcopenia Muscle. 2023;14(3):1199–1211. 10.1002/jcsm.13225

3. Valenzuela T. Efficacy of progressive resistance training interventions in older adults in nursing homes: a systematic review. J Am Med Dir Assoc. 2012;13(5):418–428. 10.1016/j.jamda.2011.11.001

4. Izquierdo M, de Souto Barreto P, Arai H, Bischoff-Ferrari HA, Cadore EL, Cesari M, et al. Global consensus on optimal exercise recommendations for enhancing healthy longevity in older adults (ICFSR). J Nutr Health Aging. 2025;29(1):100401. 10.1016/j.jnha.2024.100401

5. Borde R, Hortobágyi T, Granacher U. Dose-Response Relationships of Resistance Training in Healthy Old Adults: A Systematic Review and Meta-Analysis. Sports Med. 2015;45(12):1693–1720. 10.1007/s40279-015-0385-9

6. Latham NK, Bennett DA, Stretton CM, Anderson CS. Systematic review of progressive resistance strength training in older adults. J Gerontol A Biol Sci Med Sci. 2004;59(1):48–61. 10.1093/gerona/59.1.m48

7. Liu CJ, Latham NK. Progressive resistance strength training for improving physical function in older adults. Cochrane Database Syst Rev. 2009;2009(3):Cd002759. 10.1002/14651858.CD002759.pub2

8. Peterson MD, Rhea MR, Sen A, Gordon PM. Resistance exercise for muscular strength in older adults: a meta-analysis. Ageing Res Rev. 2010;9(3):226–237. 10.1016/j.arr.2010.03.004

9. Groen WG, Wattel EM, de Groot AJ, Meiland FJM, Hertogh C, Gerrits KHL. Exercise testing and training in frail older adults with an orthopedic impairment participating in a geriatric rehabilitation program: an international Delphi study. Eur Geriatr Med. 2023;14(5):985–997. 10.1007/s41999-023-00819-5

10. Wattel EM, Groen WG, Visser D, van der Wouden JC, Meiland FJM, Hertogh C, et al. The content of physical fitness training and the changes in physical fitness and functioning in orthopedic geriatric rehabilitation: an explorative observational study. Disabil Rehabil. 2025:1–8. 10.1080/09638288.2025.2506823

11. Wattel EM, Meiland FJM, van der Wouden JC, de Groot AJ, Hertogh C, Gerrits KHL. Barriers and facilitators for physical fitness training in orthopedic geriatric rehabilitation. A qualitative study. Disabil Rehabil. 2024;46(24):5845–5853. 10.1080/09638288.2024.2314161

12. Fragala MS, Cadore EL, Dorgo S, Izquierdo M, Kraemer WJ, Peterson MD, et al. Resistance Training for Older Adults: Position Statement From the National Strength and Conditioning Association. J Strength Cond Res. 2019;33(8):2019–2052. 10.1519/jsc.0000000000003230

13. Avers D, Brown M. White paper: Strength training for the older adult. J Geriatr Phys Ther. 2009;32(4):148–152, 158.

14. Bove AM, Lynch AD, DePaul SM, Terhorst L, Irrgang JJ, Fitzgerald GK. Test-Retest Reliability of Rating of Perceived Exertion and Agreement With 1-Repetition Maximum in Adults. J Orthop Sports Phys Ther. 2016;46(9):768–774. 10.2519/jospt.2016.6498

15. Lea JWD, O’Driscoll JM, Hulbert S, Scales J, Wiles JD. Convergent Validity of Ratings of Perceived Exertion During Resistance Exercise in Healthy Participants: A Systematic Review and Meta-Analysis. Sports Med Open. 2022;8(1):2. 10.1186/s40798-021-00386-8

16. Lagally KM, Costigan EM. Anchoring procedures in reliability of ratings of perceived exertion during resistance exercise. Percept Mot Skills. 2004;98(3 Pt 2):1285–1295. 10.2466/pms.98.3c.1285-1295

17. Morishita S, Tsubaki A, Takabayashi T, Fu JB. Relationship between the rating of perceived exertion scale and the load intensity of resistance training. Strength Cond J. 2018;40(2):94–109. 10.1519/ssc.0000000000000373

18. Bevan A, Vidoni E, Watts A. Rate of Perceived Exertion and Cardiorespiratory Fitness in Older Adults with and without Alzheimer’s Disease. Int J Exerc Sci. 2020;13(3):18–35. 10.70252/zdwc1398

19. Stuckenschneider T, Rüdiger S, Abeln V, Askew CD, Wollseiffen P, Schneider S. Rating of perceived exertion - a valid method for monitoring light to vigorous exercise intensity in individuals with subjective and mild cognitive impairment? Eur J Sport Sci. 2020;20(2):261–268. 10.1080/17461391.2019.1629632

20. Morishita S, Tsubaki A, Nakamura M, Nashimoto S, Fu JB, Onishi H. Rating of perceived exertion on resistance training in elderly subjects. Expert Review of Cardiovascular Therapy. 2019;17(2):135–142. 10.1080/14779072.2019.1561278

21. Bok D, Rakovac M, Foster C. An Examination and Critique of Subjective Methods to Determine Exercise Intensity: The Talk Test, Feeling Scale, and Rating of Perceived Exertion. Sports Med. 2022;52(9):2085–2109. 10.1007/s40279-022-01690-3

22. Desgorces FD, Thomasson R, Aboueb S, Toussaint JF, Noirez P. Prediction of one-repetition maximum from submaximal ratings of perceived exertion in older adults pre- and post-training. Aging Clin Exp Res. 2015;27(5):603–609. 10.1007/s40520-015-0334-3

23. Tiggemann CL, Pietta-Dias C, Schoenell MCW, Noll MA-O, Alberton CA-O, Pinto RA-O, et al. Rating of Perceived Exertion as a Method to Determine Training Loads in Strength Training in Elderly Women: A Randomized Controlled Study. LID - 10.3390/ijerph18157892 [doi] LID - 7892. Int J Environ Res Public Health. 2021;18(15). 10.3390/ijerph18157892

24. Yamauchi S. Rating of Perceived Exertion for Quantification of the Intensity of Resistance Exercise. International Journal of Physical Medicine & Rehabilitation. 2013;01. 10.4172/2329-9096.1000172

25. Dos Santos WDN, Siqueira GDJ, Martins WR, Vieira A, Schincaglia RM, Gentil P, et al. Reliability and Agreement of the 10-Repetition Maximum Test in Breast Cancer Survivors. Front Oncol. 2019;9:918. 10.3389/fonc.2019.00918

26. Farinatti PT, Geraldes AA, Bottaro MF, Lima MV, Albuquerque RB, Fleck SJ. Effects of different resistance training frequencies on the muscle strength and functional performance of active women older than 60 years. J Strength Cond Res. 2013;27(8):2225–2234. 10.1519/JSC.0b013e318278f0db

27. Farinatti PT, da Silva NS, Monteiro WD. Influence of exercise order on the number of repetitions, oxygen uptake, and rate of perceived exertion during strength training in younger and older women. J Strength Cond Res. 2013;27(3):776–785. 10.1519/JSC.0b013e31825d9bc1

28. Zourdos MC, Klemp A, Dolan C, Quiles JM, Schau KA, Jo E, et al. Novel Resistance Training-Specific Rating of Perceived Exertion Scale Measuring Repetitions in Reserve. J Strength Cond Res. 2016;30(1):267–275. 10.1519/jsc.0000000000001049

29. Helms ER, Cronin J, Storey A, Zourdos MC. Application of the Repetitions in Reserve-Based Rating of Perceived Exertion Scale for Resistance Training. 2016(1524-1602 (Print)). 10.1519/SSC.0000000000000218

30. Halperin I, Emanuel A. Rating of Perceived Effort: Methodological Concerns and Future Directions. Sports Med. 2020;50(4):679–687. 10.1007/s40279-019-01229-z

31. de Vet H. Measurement in medicine: a practical guide: Cambridge University Press; 2011.

32. Terwee CB, Mokkink LB, Knol DL, Ostelo RW, Bouter LM, de Vet HC. Rating the methodological quality in systematic reviews of studies on measurement properties: a scoring system for the COSMIN checklist. Qual Life Res. 2012;21(4):651–657. 10.1007/s11136-011-9960-1

33. Brzycki M. Strength Testing—Predicting a One-Rep Max from Reps-to-Fatigue. Journal of Physical Education, Recreation & Dance. 1993;64(1):88–90. 10.1080/07303084.1993.10606684

34. Steele J, Fisher J, McKinnon S, McKinnon P. Differentiation between perceived effort and discomfort during resistance training in older adults: Reliability of trainee ratings of effort and discomfort, and reliability and validity of trainer ratings of trainee effort. Journal of Trainology. 2017;6. 10.17338/trainology.6.1_1

35. Koo TK, Li MY. A Guideline of Selecting and Reporting Intraclass Correlation Coefficients for Reliability Research. J Chiropr Med. 2016;15(2):155–163. 10.1016/j.jcm.2016.02.012

36. de Vet HCW, Terwee CB, Mokkink LB, Knol DL. Reliability. In: de Vet HCW, Terwee CB, Mokkink LB, Knol DL, editors. Measurement in Medicine: A Practical Guide. Practical Guides to Biostatistics and Epidemiology. Cambridge: Cambridge University Press; 2011. p. 96–149. 10.1017/CBO9780511996214.006

37. Nuzzo JL, Pinto MD, Nosaka K, Steele J. Maximal Number of Repetitions at Percentages of the One Repetition Maximum: A Meta-Regression and Moderator Analysis of Sex, Age, Training Status, and Exercise. Sports Med. 2024;54(2):303–321. 10.1007/s40279-023-01937-7

38. Schober P, Boer C, Schwarte LA. Correlation Coefficients: Appropriate Use and Interpretation. Anesth Analg. 2018;126(5):1763–1768. 10.1213/ane.0000000000002864

39. de Vet HC, Terwee CB, Knol DL, Bouter LM. When to use agreement versus reliability measures. J Clin Epidemiol. 2006;59(10):1033–1039. 10.1016/j.jclinepi.2005.10.015

40. Mokkink LB, Eekhout I. The measurement properties reliability and measurement error explained – a COSMIN perspective. Journal of Clinical Epidemiology. 2026;190:112058. 10.1016/j.jclinepi.2025.112058

41. Marcora SM, Staiano W. The limit to exercise tolerance in humans: mind over muscle? Eur J Appl Physiol. 2010;109(4):763–770. 10.1007/s00421-010-1418-6

42. Borg GA. Psychophysical bases of perceived exertion. Med Sci Sports Exerc. 1982;14(5):377–381.

43. Bishop DJ, Beck B, Biddle SJH, Denay KL, Ferri A, Gibala MJ, et al. Physical Activity and Exercise Intensity Terminology: A Joint American College of Sports Medicine (ACSM) Expert Statement and Exercise and Sport Science Australia (ESSA) Consensus Statement. Journal of Science and Medicine in Sport. 2025. 10.1016/j.jsams.2024.11.004

44. Taga M, Sugimoto H, Momose K. Test-retest reliability of the ten-repetition maximum test in untrained young males and females. J Phys Ther Sci. 2024;36(10):598–602. 10.1589/jpts.36.598

45. Grgic J, Lazinica B, Schoenfeld BJ, Pedisic Z. Test-Retest Reliability of the One-Repetition Maximum (1RM) Strength Assessment: a Systematic Review. Sports Med Open. 2020;6(1):31. 10.1186/s40798-020-00260-z

46. Reynolds JM, Gordon TJ, Robergs RA. Prediction of one repetition maximum strength from multiple repetition maximum testing and anthropometry. J Strength Cond Res. 2006;20(3):584–592. 10.1519/r-15304.1

47. Knutzen KM, Brilla LR, Caine DJ. Validity of 1RM Prediction Equations for Older Adults. Journal of Strength and Conditioning Research. 1999;13:242–246.

48. Dello Iacono A, Henry S, Ben Ari A, Halperin I, Carey L. The Coach’s Eye: A Randomized Repeated-Measure Observational Study Assessing Coaches’ Perception of Velocity Loss During Resistance Training Exercises. Sports Medicine - Open. 2025;11. 10.1186/s40798-025-00890-1

49. Emanuel A, Har-Nir I, Obolski U, Halperin I. Seeing Effort: Assessing Coaches’ Prediction of the Number of Repetitions in Reserve Before Task-Failure. Sports Med Open. 2022;8(1):132. 10.1186/s40798-022-00526-8

50. Prkachin KM. Assessing pain by facial expression: facial expression as nexus. Pain Res Manag. 2009;14(1):53–58. 10.1155/2009/542964

