## Supplementary material for "Can we rely on perceived exertion to assess resistance training intensity in geriatric rehabilitation? Test-retest reliability and construct validity of patient-rated perceived exertion": Online Resource 1

**Table 1.** Detailed characteristics of leg press equipment per participating organisation

| **Organisation** | **Resistance direction** | **Load system** | **Increments** | **Fine adjustment (1–2.5 kg)** | **Load display (kg visible)** | **Unilateral use** | **Seat/backrest adjustability** | **Footplate characteristics** |
| --- | --- | --- | --- | --- | --- | --- | --- | --- |
| Site 1 | Push body | Weight stack | 5 kg | No | Yes | Modified unilateral use (adapted load) | Adjustable | Large |
| Site 2 | Push body | Weight stack | 5 kg | No | Yes | Modified unilateral use (adapted load) | Adjustable | Large |
| Site 3 | Push load | Pneumatic | 0.1 kg | Yes | Yes | Dedicated unilateral mode | Standard | Small |
| Site 4 | Push body | Weight stack | 5 kg | No | Yes | Modified unilateral use (adapted load) | Adjustable | Large |
| Site 5 | Push body | Weight stack | 5 kg | No | Yes | Modified unilateral use (adapted load) | Adjustable | Large |
| Site 6 | Push load | Weight stack | 5 kg | Yes | Yes | Dedicated unilateral mode | Adjustable | Small |
| Site 7 | Push body | Weight stack | 5 kg | Yes | Yes | Dedicated unilateral mode | Adjustable | Large |
| Site 8 | Push load | Weight stack | 5 kg | No | Yes | Modified unilateral use (adapted load) | Adjustable | Small |

**Table 2.** Test–retest reliability of estimated 1RM, patient-rated RPE, physiotherapist-rated RPE and RIR in the full group and the bilateral and unilateral subgroups

ICC for absolute agreement (95% CI)

| **Measure** | **Full group (N = 65)** | **Bilateral (n = 48)** | **Unilateral (n = 17)** |
| --- | --- | --- | --- |
| Patient-rated RPE | 0.23 (−0.02–0.45) | 0.13 (−0.16–0.40) | 0.40 (−0.11–0.73) |
| Estimated 1RM | 0.93 (0.86–0.96) | 0.90 (0.80–0.95) | 0.95 (0.66–0.98) |
| Physiotherapist-rated RPE | 0.45 (0.23–0.62) | 0.43 (0.16–0.63) | 0.38 (−0.13–0.72) |
| RIR | 0.62 (0.44–0.75) | 0.55 (0.32–0.72) | 0.50 (0.06–0.78) |

ICC = intraclass correlation coefficient; RPE = rating of perceived exertion; 1RM = one-repetition maximum; 10RM = ten-repetition maximum; RIR = repetitions in reserve; CI = confidence interval.

RIR was missing for one patient at measurement 2 (full group: N = 64; bilateral subgroup: n = 47).

**Table 3.** Variance components for test–retest reliability of patient-rated RPE, estimated 1RM, physiotherapist-rated RPE and repetitions in reserve

| **Measure** | **σ² patient** | **σ² occasion** | **σ² residual** |
| --- | --- | --- | --- |
| Patient-rated RPE | 1.07 | 0.00 | 3.61 |
| Estimated 1RM | 1076.65 | 15.25 | 66.00 |
| Physiotherapist-rated RPE | 1.67 | 0.00 | 2.08 |
| RIR | 6.60 | 0.14 | 3.99 |

Variance components estimated using restricted maximum likelihood (REML). σ² patient = between-person variance; σ² occasion = systematic variance between measurement occasions; σ² residual = residual unexplained variance. SEM agreement = √(σ² occasion + σ² residual).

RPE = rating of perceived exertion; 1RM = one-repetition maximum; RIR = repetitions in reserve; SEM = standard error of measurement.
